# Hospital Sanitation and Hand Hygiene in Accra: Functionality, Management, and User Experience

**DOI:** 10.64898/2026.12.10.26370197

**Authors:** Sally Pearl Davordzie, Alberta Teye Agudey, Steve Manortey

## Abstract

**Background:** Sanitation and hand hygiene are central to infection prevention and patient safety in healthcare facilities, yet urban hospitals in low- and middle-income countries often struggle with infrastructure, supply, and maintenance problems that undermine service quality.

**Methods:** We conducted a descriptive cross-sectional study across four hospitals (primary to tertiary level) in the Accra Metropolis, Ghana, surveying 311 patients and caregivers through stratified systematic random sampling and interviewing 13 sanitation and infection prevention staff through convenience sampling. Data were collected with structured questionnaires and analyzed using descriptive statistics and univariate summaries.

**Results:** Most users (70.7%) found toilets easy to locate, but cleanliness ratings were split almost evenly between good (35.1%), fair (33.4%), and poor (31.5%). Unpleasant odours affected 63.3% of respondents. Water (55.9%), soap (41.2%), and tissue (41.5%) were not reliably available, and 64.0% rated their handwashing ability as poor. Staff described structured cleaning schedules and regular supervision, though 87.5% reported severe shortages of cleaning materials. The most commonly cited institutional challenges were inadequate cleaning staff (76.9%), funding constraints (53.8%), weak supervision (53.8%), and high patient loads (46.2%).

**Conclusion:** Hospital sanitation facilities in Accra are only partially functional, held back by logistical and operational gaps. Investment in hygiene supplies, staffing, maintenance response, and standardized monitoring is needed to improve user satisfaction, reduce the risk of healthcare-associated infections, and provide dignified, safe clinical environments in these high-density urban settings.

## 1. Introduction

Water, sanitation, and hygiene (WASH) services are widely recognized as a foundation for safe care delivery and effective infection prevention and control (IPC) in health facilities. The WHO/UNICEF Joint Monitoring Programme (JMP) holds that clean toilets, reliable water, and accessible hand hygiene stations at points of care are minimum requirements for patient safety, dignity, and quality of care. However, many facilities still lack these essentials. JMP data indicate that approximately 21% of healthcare facilities lack basic sanitation, while about one-quarter have no functional hand hygiene facilities at critical care points (WHO & UNICEF, 2020). Where sanitation and hand hygiene are inadequate, healthcare-associated infections (HAIs) spread more easily, hospital stays lengthen, treatment costs rise, and public trust in the health system erodes (WHO, 2019).

These gaps fall disproportionately on low- and middle-income countries (LMICs), and especially on sub-Saharan Africa, where facilities contend with ongoing infrastructural, logistical, and operational constraints. Even where sanitation infrastructure physically exists, it does not always work reliably: intermittent water supply, inconsistent soap and cleaning-material stock, inadequate staffing, and weak maintenance all take a toll (Cronk & Bartram, 2018). High patient volumes add further strain, wearing down facilities faster than cleaning capacity can keep up, so toilets and handwashing stations can exist on paper while remaining unusable or unhygienic in practice. Multi-country assessments point to the same conclusion: coverage figures alone do not capture whether services actually function, which is why assessments need to look past infrastructure counts to real-world functionality and management (Kanyangarara *et al.*, 2021).

Ghana’s national policies, including the Ghana Health Service (GHS) IPC guidelines and broader environmental sanitation frameworks, are meant to raise WASH standards in health facilities. Even so, facility-level assessments using tools such as the WHO Water and Sanitation for Health Facility Improvement Tool (WASH FIT) continue to find shortcomings, particularly around sanitation and hygiene (Ashinyo *et al.*, 2021), and recent work in Ghanaian hospitals has documented gaps in basic hygiene resources, uneven environmental cleaning, and only moderate hand hygiene implementation (Dubik *et al.*, 2024). The Accra Metropolis, Ghana’s most densely populated urban area, is a useful case in point: its hospitals operate well beyond their designed capacity, serving large, mobile populations with heavy daily patient and caregiver traffic. Under this kind of pressure, even a small disruption to water supply or cleaning schedules can quickly erode hygiene conditions and raise infection risk.

Despite growing interest in healthcare WASH in Ghana, evidence gaps remain. Most studies address broad WASH readiness or infection-prevention structures rather than detailed, user-centered evaluations of the toilets and hand hygiene stations people actually use, and few combine the perspectives of patients, caregivers, and frontline staff, even though all three are needed to understand how well sanitation services function under routine conditions. This study addresses that gap using the Input-Process-Output-Outcome (IPOM) framework, which links structural resources (inputs) and operational practices (processes) to observable service conditions (outputs) and broader health effects (outcomes) (Donabedian, 2003; Peters *et al.*, 2013). This framework allows for a fuller picture of how institutional capacity, management practices, and logistical constraints together shape sanitation performance in high-pressure urban hospitals.

This study examined the condition, functionality, management, and user experience of sanitation and hand hygiene facilities across four hospitals at different levels of care in the Accra Metropolis. Using a descriptive cross-sectional design, we surveyed 311 patients and caregivers and interviewed 13 sanitation and IPC staff to identify systemic bottlenecks and generate context-specific evidence. The findings are intended to inform hospital administrators, the Ghana Health Service, and policymakers working to strengthen WASH infrastructure, improve operational management, and support patient-centered care in urban healthcare settings

## 2. Methods

### 2.1 Study design and setting

A descriptive cross-sectional survey was conducted across four hospitals in the Accra Metropolis, Ghana: Nima Government Clinic (primary/sub-district level), Pentecost Hospital, Madina (district level), Greater Accra Regional Hospital (secondary/tertiary level), and 37 Military Hospital (tertiary/UN Level IV). These facilities were purposively selected to represent varying levels of care, patient volumes, and operational capacities within a high-density urban healthcare context.

### 2.2 Study population and sampling

The target population comprised patients, caregivers, and hospital staff. Patients and caregivers were eligible if they were aged ≥18 years and had used hospital sanitation or hand hygiene facilities during their visit. Individuals aged <18 years or with no recent facility exposure were excluded. Staff inclusion required current clinical or non-clinical employment with ≥6 months of continuous service; temporary, locum, or unavailable personnel were excluded.

Patients and caregivers were recruited using stratified systematic random sampling proportional to estimated daily attendance across outpatient departments, wards, and waiting areas. The required sample size was calculated using the Yamane formula;

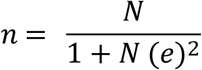

Where

n = sample size

N = Population of targeted study participants (1,400)

e = margin of error = 0.05

Therefore;

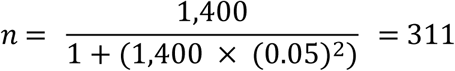

To account for non-response and incomplete questionnaires, a 10% non-response rate was estimated for the calculated sample (≈ 31) and added to it, bringing the total working sample to 342. Key staff informants (infection prevention and control officers, nursing administrators, facility managers, and cleaning supervisors) were selected using convenience sampling (2–3 per facility) to capture detailed operational and management perspectives.

### 2.3 Data collection instruments and procedures

Data were collected over a four-week period (12^th^ May 2026 and 1^st^ June 2026) using two structured questionnaires adapted from WHO WASH assessment guidelines and aligned with the Input–Process–Output–Outcome (IPOM) framework. The patient/caregiver instrument captured socio-demographics, facility accessibility, cleanliness, privacy, environmental conditions, and availability of hygiene resources (water, soap, and tissue), overall functionality, comfort, waiting times, handwashing ability, staff encouragement, and satisfaction. The staff instrument assessed cleaning routines, supervision practices, reporting systems, management responsiveness, material adequacy, maintenance delays, institutional constraints, and IPC training.

Both instruments were pre-tested in a comparable urban healthcare facility to assess clarity, logical flow, and reliability. Minor revisions were made to ambiguous items before main data collection. Trained research assistants administered questionnaires in non-disruptive locations during routine hours. Completed forms were reviewed daily for completeness and securely stored prior to data entry.

### 2.4 Variables and measures

Primary outcomes included user-reported facility functionality, cleanliness ratings, hygiene resource availability, effective handwashing ability, and overall satisfaction. Process variables encompassed adherence to cleaning schedules, frequency of supervision, use of monitoring checklists, management responsiveness, and adequacy of cleaning materials. Institutional and logistical constraints (e.g., staffing levels, funding, water reliability, maintenance delays, patient load, and training gaps) were recorded as categorical or binary variables. All measures utilized standardized Likert-type and categorical response options consistent with WHO WASH FIT indicators.

### 2.5 Data analysis

Data were entered, cleaned, and analysed using Stata version 19. Incomplete or inconsistent questionnaires were excluded after daily verification. Descriptive statistics (frequencies, percentages, means, and standard deviations) were computed to summarize respondent characteristics, facility conditions, management practices, and user experiences. Univariate analyses were performed to profile perceptions across facility types and respondent groups. Results are presented narratively and in tabular format.

### 2.6 Ethical considerations

Ethical approval was obtained from the Ensign Global University Ethics Review Committee and the Ghana Health Service Ethics Review Committee prior to fieldwork. Administrative permissions were secured from the management of each participating hospital. Written informed consent was obtained from all participants after explaining the study’s purpose, voluntary nature, and right to withdraw without penalty. No personally identifiable information was collected; all responses were anonymized. Data were stored on password-protected devices accessible only to the principal investigator and authorized research assistants, in compliance with institutional data protection standards.

## 3. Results

### 3.1 Socio-Demographic Characteristics

The final analytical sample comprised 311 patients and caregivers. The majority were female (51.8%, n=161), and patients constituted 64.3% (n=200) of respondents, with caregivers accounting for 35.7% (n=111). Age distribution was broad, reflecting diverse hospital utilization patterns: the largest single age group was 19–24 years (16.1%, n=50), followed by 25–29 years (13.8%, n=43) and 30–34 years (12.5%, n=39). Notably, older adults (≥60 years) represented 11.3% (n=35) of the sample, indicating substantial utilization by elderly populations. Demographic profiles were comparable across the four participating facilities **(Table 1)**.

**Table 1.** Socio-Demographic Characteristics.

| **Variable** | **Category** | **Frequency (n)** | **Percentage (%)** |
|---|---|---|---|
| **Age (years)** | Below 19 | 8 | 2.57 |
|  | 19–24 | 50 | 16.08 |
|  | 25–29 | 43 | 13.83 |
|  | 30–34 | 39 | 12.54 |
|  | 35–39 | 39 | 12.54 |
|  | 40–44 | 30 | 9.65 |
|  | 45–49 | 29 | 9.32 |
|  | 50–54 | 19 | 6.11 |
|  | 55–59 | 19 | 6.11 |
|  | 60+ | 35 | 11.25 |
| **Sex** | Female | 161 | 51.77 |
|  | Male | 150 | 48.23 |
| **Respondent Status** | Patient | 200 | 64.31 |
|  | Caregiver | 111 | 35.69 |

### 3.2 Functional Status of Sanitation Facilities

Accessibility was generally favourable, with 70.7% (n=220) of users reporting that toilets were easy to locate; however, 29.3% (n=91) experienced difficulty navigating to facilities. Perceptions of cleanliness were highly variable. For toilets, ratings were evenly distributed: 35.1% (n=109) good, 33.4% (n=104) fair, and 31.5% (n=98) poor. Handwashing facility cleanliness followed a similar pattern: 36.0% (n=112) good, 32.2% (n=100) fair, and 31.8% (n=99) poor.

Environmental conditions mirrored these inconsistencies: privacy was rated good by 34.1% (n=106) but poor by 30.9% (n=96); waste bin conditions were rated good by 36.7% (n=114) and poor by 28.3% (n=88). Unpleasant odours were reported by a clear majority (63.3%, n=197) **(Table 2)**.

**Table 2.** Cleanliness, Privacy, and Environmental Conditions.

| **Variable** | **Category** | **Frequency (n)** | **Percentage (%)** |
|---|---|---|---|
| **Toilet Cleanliness** | Good | 109 | 35.05 |
|  | Fair | 104 | 33.44 |
|  | Poor | 98 | 31.51 |
| **Handwashing Cleanliness** | Good | 112 | 36.01 |
|  | Fair | 100 | 32.15 |
|  | Poor | 99 | 31.83 |
| **Privacy of Facilities** | Good | 106 | 34.08 |
|  | Fair | 109 | 35.05 |
|  | Poor | 96 | 30.87 |
| **Waste Bin Condition** | Good | 114 | 36.66 |
|  | Fair | 109 | 35.05 |
|  | Poor | 88 | 28.30 |
| **Presence of Bad Odour** | Yes | 197 | 63.34 |
|  | No | 114 | 36.66 |

The availability of essential hygiene resources was suboptimal. Slightly more than half of respondents (56.0%, n=174) reported consistent water availability, while soap and tissue were consistently available to only 41.2% (n=128) and 41.5% (n=129) of users, respectively. Overall, 56.3% (n=175) of respondents considered sanitation facilities functional, whereas 43.7% (n=136) reported non-functionality due to broken fixtures, missing supplies, or unhygienic conditions **(Table 3)**.

**Table 3.**
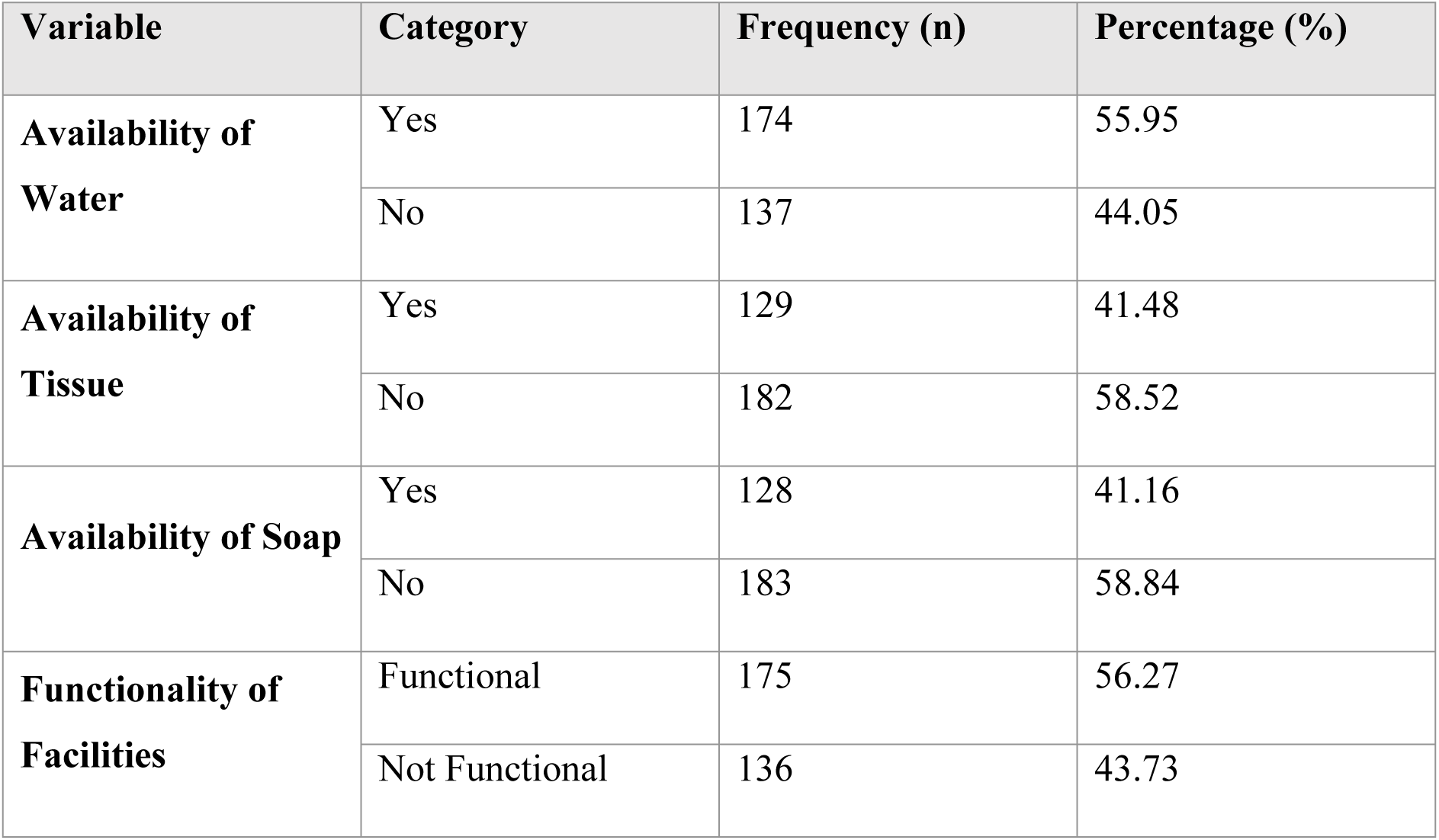
Availability of Hygiene Resources and Functionality.

### 3.3 User Experience and Satisfaction

User comfort exhibited a tripartite distribution: 35.4% (n=110) rated it as good, 32.5% (n=101) neutral, and 32.2% (n=100) poor. Waiting times were acceptable for most users, with 68.5% (n=213) waiting ≤5 minutes (34.1% no wait; 34.4% <5 minutes), while 31.5% (n=98) waited longer, including 12.2% (n=38) who waited >10 minutes. Overall hygiene conditions were perceived as good by 37.6% (n=117), neutral by 31.5% (n=98), and poor by 30.9% (n=96) **(Table 4)**.

**Table 4.** User Experience and Comfort.

| **Variable** | **Category** | **Frequency (n)** | **Percentage (%)** |
|---|---|---|---|
| **Comfort Using Facilities** | Good | 110 | 35.37 |
|  | Neutral | 101 | 32.48 |
|  | Poor | 100 | 32.15 |
| **Waiting Time to Use Facilities** | No waiting | 106 | 34.08 |
|  | <5 minutes | 107 | 34.41 |
|  | 5–10 minutes | 60 | 19.29 |
|  | >10 minutes | 38 | 12.22 |

Handwashing capability emerged as a critical deficit. None of the respondents (0%) rated their ability to wash hands effectively as good; 36.0% (n=112) reported neutral ability, and 64.0% (n=199) rated it as poor. Institutional support for hygiene practices was also limited, with 44.4% (n=138) rating staff encouragement as poor. Overall satisfaction reflected these mixed conditions: 49.2% (n=153) were satisfied or very satisfied, 15.8% (n=49) remained neutral, and 35.0% (n=109) were dissatisfied or very dissatisfied **(Table 5)**.

**Table 5.** Perceptions of Hygiene, Handwashing Ability, Staff Support and Overall Satisfaction.

| **Variable** | **Category** | **Frequency (n)** | **Percentage (%)** |
|---|---|---|---|
| **Overall Hygiene Condition** | Good | 117 | 37.62 |
|  | Neutral | 98 | 31.51 |
|  | Poor | 96 | 30.87 |
| **Ability to Wash Hands** | Neutral | 112 | 36.01 |
|  | Poor | 199 | 63.99 |
|  | Good | 99 | 31.83 |
|  | Neutral | 74 | 23.79 |
| **Staff Encouragement on Hygiene** | Poor | 138 | 44.37 |
| **Overall Satisfaction** | Very satisfied | 50 | 16.08 |
|  | Satisfied | 103 | 33.12 |
|  | Neutral | 49 | 15.76 |
|  | Dissatisfied | 57 | 18.33 |
|  | Very dissatisfied | 52 | 16.72 |

### 3.4 Management Practices and Staff Perspectives

Key informant interviews with 13 sanitation and IPC staff revealed strong formal structures but significant operational gaps. All respondents (100%) confirmed that toilets are cleaned according to fixed schedules and that cleaning staff respond promptly when facilities become soiled. Regular supervision (100%) established reporting systems (100%), and clear lines of communication for reporting issues (100%) were universally acknowledged. However, 87.5% (n=10) reported severe shortages of cleaning materials, and 71.4% (n=5) indicated that cleaning checklists or logs were not routinely used.

Management commitment appeared high in principle (100% agreed that sanitation is prioritized), but implementation was inconsistent. Less than half of staff (53.8%, n=7) considered supervision effective. More critically, 84.6% (n=11) reported that sanitation issues were not addressed in a timely manner, and 76.9% (n=10) cited poor communication between management and frontline sanitation staff **(Table 6)**.

**Table 6.** Cleaning, Monitoring, Supervision and Management Practices.

| **Variable** | **Category** | **Frequency (n)** | **Percentage (%)** |
|---|---|---|---|
| **Cleaning schedule** | Agree | 13 | 100 |
| **Prompt response** | Agree | 13 | 100 |
| **Adequate materials** | Disagree | 10 | 87.50 |
|  | Agree | 3 | 12.50 |
| **Regular supervision** | Agree | 7 | 100 |
| **Use of checklists** | Disagree | 5 | 71.43 |
|  | Agree | 2 | 28.57 |
| **Reporting system exists** | Agree | 7 | 100 |
| **Know who to contact** | Agree | 13 | 100 |
| **Management prioritizes sanitation** | Agree | 13 | 100 |
| **Effective supervision** | Agree | 7 | 53.85 |
|  | Disagree | 6 | 46.15 |
| **Issues addressed timely** | Disagree | 11 | 84.62 |
|  | Agree | 2 | 15.38 |
| **Staff encouraged to report** | Agree | 13 | 100 |
| **Communication effective** | Disagree | 10 | 76.92 |
|  | Agree | 3 | 23.08 |

### 3.5 Institutional and Logistical Challenges

Staff identified multiple systemic constraints affecting sanitation performance. The most frequently cited challenge was inadequate cleaning staff (76.9%, n=10). Equal proportions (53.8% each, n=7) identified inadequate toilet numbers, weak supervision, and lack of dedicated funding as major barriers. Moderate constraints (46.2% each, n=6) included water shortages, lack of cleaning materials, and high patient load. Less prominent but notable issues included lack of soap (30.8%, n=4), delayed maintenance responses (30.8%, n=4), and poor staff attitude (23.1%, n=3) **(Table 7)**.

**Table 7.**
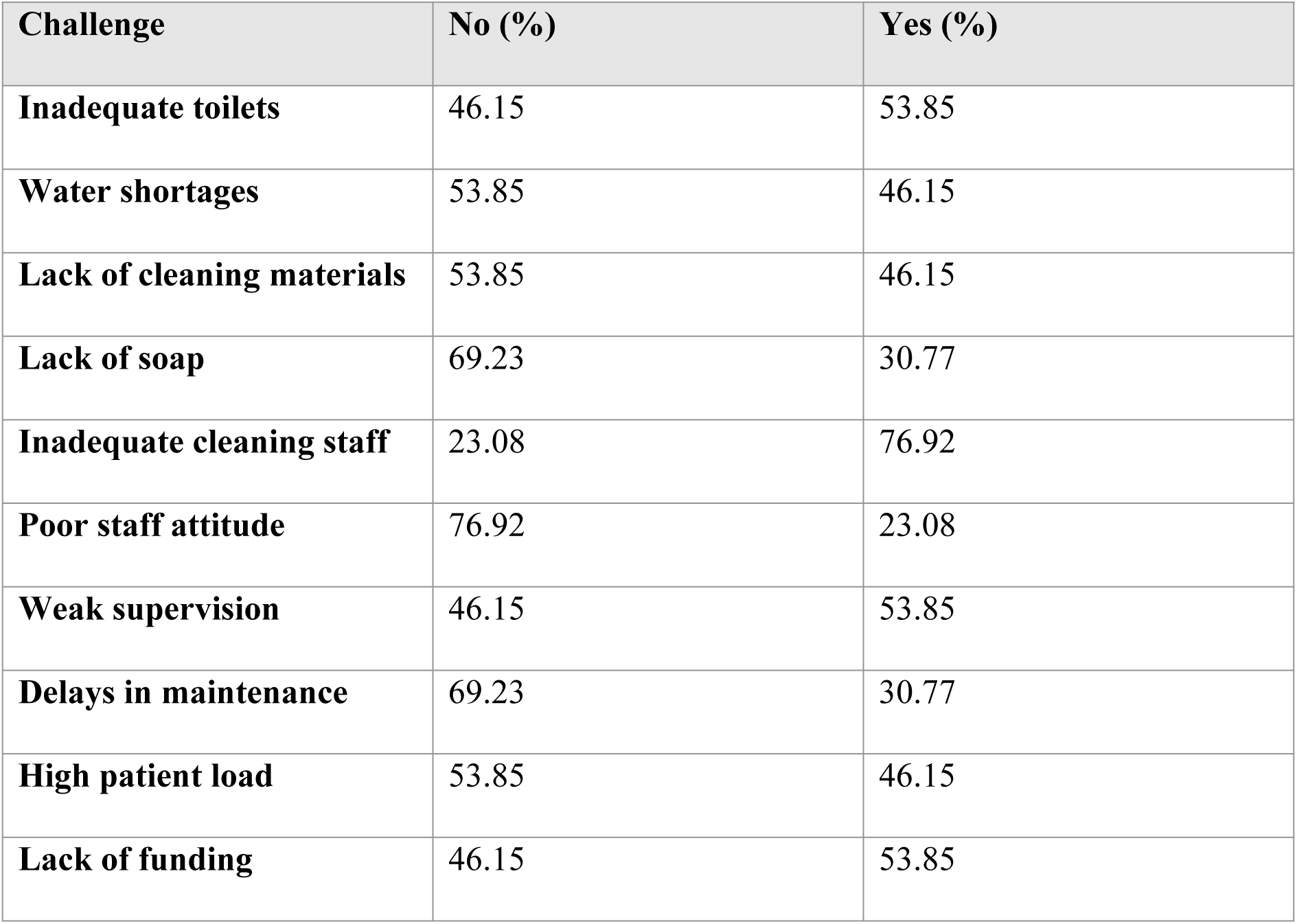
Reported Challenges Affecting Sanitation Services.

Institutional capacity-building showed mixed results. Nearly half of staff (46.2%, n=6) had received IPC training within the past year, 23.1% (n=3) received older training, and 30.8% (n=4) had received no training. When asked for system improvements, 46.2% (n=6) prioritized increased funding, while 15.4% (n=2) each emphasized better materials, additional training, and reliable water supply. Only 7.7% (n=1) recommended increasing sanitation staff **(Table 8)**

**Table 8.** IPC Training and Suggested Improvements.

| **Variable** | **Category** | **Frequency (n)** | **Percentage (%)** |
|---|---|---|---|
| **IPC Training** | No | 4 | 30.77 |
|  | Yes (old) | 3 | 23.08 |
|  | Yes (recent) | 6 | 46.15 |
| **Improvement** | Funding | 6 | 46.15 |
|  | Materials | 2 | 15.38 |
|  | Training | 2 | 15.38 |
|  | Water | 2 | 15.38 |
|  | More staff | 1 | 7.69 |

## 4. Discussion

Taken together, these findings point to a gap between presence and performance in urban Ghanaian hospitals: sanitation infrastructure is largely in place, but operational shortfalls limit how consistently it functions, how satisfied users are, and how much it contributes to infection prevention. Read through the Input–Process–Output–Outcome (IPOM) framework, the basic inputs (toilets, handwashing stations) are present, but weak supporting resources, maintenance protocols, and accountability constrain the processes built on top of them, which in turn produces uneven outputs (cleanliness, resource availability) and weakens the outcomes that matter most (handwashing capability, user satisfaction). This matches broader evidence from LMICs, where healthcare WASH services more often fall short on functionality than on the outright absence of infrastructure (WHO & UNICEF, 2020; Cronk & Bartram, 2018).

The near-even split in cleanliness ratings, together with the high rate of unpleasant odors (63.3%), points to environmental hygiene maintenance that is inconsistent rather than absent. Facilities were generally easy to find but almost a third still struggled to navigate to them, which suggests that having a facility is not the same as making it easy to use in a crowded setting. This matches patterns seen elsewhere in sub-Saharan Africa, where sanitation infrastructure exists but deteriorates quickly under heavy patient loads when cleaning frequency and maintenance do not keep pace (Kanyangarara *et al.*, 2021; WHO, 2019). Similarly, the patchy availability of water (56.0%), soap (41.2%), and tissue (41.5%) reflects supply chain weaknesses documented elsewhere in Ghanaian facilities (Ashinyo *et al.*, 2021; Nsiah *et al.*, 2022). In IPOM terms, these are input shortfalls that undermine day-to-day hygiene processes, and in turn the output of a usable, dignified sanitation environment.

The starkest finding is that 64.0% of respondents rated their ability to wash hands effectively as poor, and none rated it as good. Hand hygiene remains the single most effective intervention against healthcare-associated infections, yet infrastructural and logistical barriers routinely get in its way in LMIC settings (Storr *et al.*, 2017; Dubik *et al.*, 2024). Without reliable water and soap at the point of care, hand hygiene stops being a routine safety habit and becomes a logistical problem, raising cross-contamination risk for patients, caregivers, and staff alike. Ghana-specific assessments report the same pattern, with infrastructure and supply consistently lagging behind training and policy (Dubik *et al.*, 2024; Yawson & Hesse, 2013). For infection prevention this is a meaningful vulnerability, and it matters more in high-throughput urban hospitals where the chance of pathogen transmission is already elevated.

Management practices show a similar disconnect between policy and practice. Staff uniformly described structured cleaning schedules, regular supervision, and formal reporting mechanisms, but execution fell well short of these commitments. Most staff reported shortages of cleaning materials (87.5%), absence of monitoring checklists (71.4%), delayed maintenance response (84.6%), and poor communication between management and frontline staff (76.9%), a familiar pattern in which policy commitment is not backed by the operational support needed to sustain it (Peters *et al.*, 2013; Kruk *et al.*, 2018). The absence of standardized cleaning logs suggests supervision is largely informal rather than data-driven, which limits accountability and makes continuous improvement harder. WHO guidance similarly holds that sustainable WASH performance depends not just on infrastructure but on structured routines, responsive maintenance, and performance tracking (WHO & UNICEF, 2021).

Institutional and logistical constraints appear to be the main drivers of poor sanitation performance. Inadequate cleaning staff (76.9%), funding limitations (53.8%), and high patient loads (46.2%) reflect the kind of resource misalignment common in urban LMIC hospitals, where non-clinical services are often deprioritized in budget decisions (Kruk *et al.*, 2018; Cronk & Bartram, 2018). Poor staff attitude was the least-cited challenge (23.1%), which suggests the problem is mostly structural rather than behavioral, a distinction that matters for intervention design, since it points toward institutional capacity, supply chain resilience, and workload-appropriate staffing rather than individual compliance. The finding that 30.8% of sanitation/IPC staff had received no recent training also points to a gap in continuous professional development, which staff need to keep pace with evolving IPC guidelines (Storr *et al.*, 2017).

User satisfaction and comfort tracked the variability in facility conditions, with close to half of respondents reporting dissatisfaction or neutrality. Quality-of-care frameworks treat environmental conditions as central to respectful, dignified care, with a real influence on patient trust and future healthcare-seeking behaviour (Afulani *et al.*, 2019; Bouzid *et al.*, 2020). The mixed satisfaction scores here likely reflect the combined effect of unreliable resource availability, odour, privacy concerns, and limited staff encouragement around hygiene. These are not simply amenity issues, they are part of patient-centred care and institutional accountability.

## Limitations and Strengths

This study has several limitations. Its cross-sectional design rules out causal inference and captures perceptions at a single point in time, which may shift with seasonal water availability or temporary supply disruptions. Self-reported data from patients, caregivers, and staff are also subject to social desirability and recall bias. The staff sample, though useful for management insight, was small and non-probabilistic, which limits how far the institutional findings can be generalized. The study was also limited to urban hospitals in the Accra Metropolis, so the findings may not fully carry over to rural or peri-urban facilities with different patient volumes and resources. Even so, the study has real strengths: it brings together patient, caregiver, and staff perspectives across multiple levels of care for a fuller picture of sanitation performance, and the IPOM framework organizes the findings into systems-level insights that should be useful to facility managers, policymakers, and WASH programme implementers.

## Conclusion and Policy Implications

Sanitation and hand hygiene services in the Accra hospitals studied here are only partially functional, held back by gaps in supplies, staffing, maintenance response, and operational monitoring. Infrastructure and management commitment are both present, but inconsistent execution undermines user satisfaction and the services’ infection-prevention value. Closing these gaps calls for a systems-oriented approach that aligns inputs, processes, and accountability. Hospital administrators and the Ghana Health Service should set aside dedicated WASH budget lines, establish buffer stock policies for hygiene consumables, adopt standardized monitoring tools such as WASH FIT, and scale sanitation staffing to patient volume. Building user feedback into routine quality-improvement cycles would help keep sanitation services responsive, dignified, and aligned with national IPC standards. Future work should use longitudinal designs and direct observational audits alongside user-reported data, to track WASH functionality more rigorously and connect it to healthcare-associated infection rates in high-density urban settings.

## Data Availability

NO authors have competing interests

## Notes

### Competing Interest Statement

The authors have declared no competing interest.

### Author Declarations

Ensign Global University Ethical Review Board Ghana Health Service

